# Biosafety Knowledge, Practice and Attitude among Medical Laboratory Personnel in Selected Hospitals in Bayelsa State, Nigeria

**DOI:** 10.64898/2026.12.15.26370540

**Authors:** Ughweroghene Kingston Omo-Emmanuel, Feyisayo Ebenezer Jegede, Nsikak Godwin Etim

## Abstract

**Background:** Poor biosafety knowledge and practice are major causes of laboratory accidents, yet data from Bayelsa State, Nigeria, are scarce. We assessed biosafety awareness, practice and attitude among medical laboratory personnel and factors associated with knowledge, practice and needle-prick injury.

**Methods:** In this cross-sectional survey, 101 medical laboratory personnel from 10 health facilities completed a self-administered semi-structured questionnaire before a biosafety and fire safety workshop in Yenagoa in February 2017. Analyses (SPSS 20) used descriptive statistics, Mann–Whitney or Kruskal–Wallis tests, multivariable linear regression for knowledge and practice scores, and Fisher’s exact or χ^2^ tests with multivariable logistic regression for lifetime needle-prick injury.

**Results:** Participants (57 females, 56.4%) had a mean age of 33.8 ± 7.0 years. Only 36 (35.6%) had attended formal biosafety training, 49 (48.5%) correctly identified the minimum biosafety level for a testing laboratory, and 37 (36.6%) had a safety handbook. Personal protective equipment use was reported by 86 (85.1%), and 47 (46.5%) were vaccinated against hepatitis B. Only 14 (13.9%) had a functional biosafety cabinet, 31 (30.7%) knew how to use one, and 61 (60.4%) did not know how to maintain one or safely use a centrifuge. Formal training was the only significant correlate of knowledge (+7.4 points, 95% CI 1.7–13.1) and practice (+7.8 points, 95% CI 0.8–14.9) scores after adjustment. Lifetime needle-prick injury was reported by 37 (36.6%) and was independently associated with the absence of accident records (adjusted OR 3.11, 95% CI 1.05–9.18).

**Conclusions:** Awareness and practice of biosafety and fire safety were suboptimal, which may reflect limited training, lack of biosafety manuals and inadequate infrastructure. Training was independently associated with better knowledge and practice, but hepatitis B vaccination and handbook availability did not differ by training, indicating that supplies, supervision and incident recording must accompany targeted training and retraining.

## Introduction

Medical laboratories can be hazardous places to work as laboratory workers are exposed to numerous potential hazards, including biological, chemical, physical and radioactive hazards. This is because work carried out in medical laboratories involves dangerous biological materials with high communicability potential, chemicals and radioactive substances. Medical laboratory-acquired infections in health facilities can occur through injuries from needle pricks with contaminated needles [1], eye and broken skin contact with infected body fluids or inhalation of aerosols from manipulation of biological pathogens or specimens. The rate of incidences of laboratory-acquired infections in hospitals is greatly reduced if laboratory personnel are well trained, competent, and aware of and adhere to, standard biosafety standards and procedures [2,3] so the need for increased awareness creation.

Data evidence indicated that biosafety promotes safe laboratory practices, procedures and proper use of laboratory equipment, including waste generation and management in facilities by laboratory workers. It involves the development and implementation of workflow design, substitution where necessary, administrative policies, work practices, facility infection prevention and control practices and safety of equipment to prevent transmission of biological agents to workers, other persons and the environment [2]. It is an important area needing attention and periodic review in medical laboratory settings worldwide, especially in developing countries where standard requirements and operating procedures are often not available or not followed properly, even when requirements and policy frameworks are available [3,4].

Several reported accidents that occur in the medical laboratory were due to a lack of proper knowledge regarding laboratory measures, which includes needle stick injuries, indifferent attitude and improper implementation of safe laboratory practices [5–9]. When safety policy frameworks and standard operating procedures are available, the challenge is the lack of awareness of such biosafety practices, which invariably promotes occupational safety hazards among Medical Laboratory personnel. Such lack of awareness would expose Medical Laboratory workers directly or indirectly to hazards and pathogens daily in workplaces, in addition to the spread of infections to others and the environment [8–10].

Recent studies show that gaps persist elsewhere in Nigeria and in other African countries. At the Federal Medical Centre, Katsina, 54.0% of laboratory personnel reported formal biosafety training and only 17.5% knew that a laboratory safety manual was available [4]. At the NCDC National Reference Laboratory in Abuja, 92.5% of respondents reported initial biosafety orientation, yet observed practices only partially conformed to standard operating procedures [11,12]. In Togo, only 49.1% of laboratory professionals had good biosafety knowledge, and prior training improved knowledge but not attitude or practice scores [13]. Sharps injuries and incomplete hepatitis B vaccination also remain common among Nigerian health workers [1]. Since the present data were collected, the WHO Laboratory Biosafety Manual has moved to a risk-based approach that no longer relies on risk groups or biosafety levels [2], and ISO 15189:2022 refers laboratories to ISO 35001 for Biorisk management and aligns its safety requirements with ISO 15190 [14–16]. However, in Bayelsa State, Nigeria, data on the level of awareness and practices of biosafety among Medical Laboratory personnel are scarce. The 2017 Bayelsa data therefore will provide a baseline against which current practice and the effect of these developments can be assessed.

This study aimed to determine the level of knowledge, practices and attitude to biosafety among Medical Laboratory personnel working in selected hospitals in Bayelsa state and to identify factors associated with knowledge, practice and needle-prick injury with a view to providing data to help in designing targeted interventions such as training, mentorship, and support for implementation of biosafety practices for Medical Laboratory personnel working in health facility laboratories.

## Materials and Methods

This study was a quantitative, cross-sectional survey to assess awareness and practice of Biosafety among 101 Medical Laboratory personnel working in 10 health facilities in Bayelsa State, Nigeria who were participants at a workshop on laboratory biosafety and fire safety at the Federal Medical Centre Yenagoa, Bayelsa State, South-South geopolitical Zone of Nigeria in February 13-17^th^, 2017. The 101 participants from the 10 health facilities were selected by convenience sampling as the training venue could not accommodate more than 101 participants. The training was for them to benefit from Continuing Professional Development (CPD) required for renewal of their license to practice as Medical Laboratory Personnel. The assessment involved all medical laboratory personnel regardless of their age, educational qualification, sex, expertise, marital status, years of laboratory experience, laboratory specialty and ethnicity. The questionnaire was completed by each participant, after providing written informed consent, before the start of the workshop on February 13^th^, 2017, so the responses reflect baseline awareness and practice and were not influenced by the workshop content. The study is reported in accordance with the STROBE statement for cross-sectional studies [17].

### Study Area

The study was carried out in Yenagoa, the capital of Bayelsa State, Nigeria. Bayelsa state is located in the coastal southern part of Nigeria, lying between latitude 4°39’ 50.5080’’N and longitude 6° 2’ 13.1532’’ E. According to the Bayelsa State Strategic Health Development Plan 2010-2015, the state has 167 primary health care facilities, 37 secondary health facilities and 35 private clinics and hospitals across its eight (8) Local Government Areas, and two (2) tertiary health facilities, Federal Medical Centre Yenagoa and Niger Delta University Teaching Hospital Okolobiri [18].

### Data Collection Tool

The tool used for data collection for this research was a self-administered questionnaire developed and administered on each of the participants after securing their informed consent to participate in the study. The questionnaire was developed based on available standard texts [19,20] and was pre-tested among 10 Medical laboratory Personnel at the Niger Delta University Teaching Hospital, Okolobiri, Bayelsa State. After pre-testing no modifications were made to the questionnaire. The instrument was adapted from published sources and pre-tested for clarity only; formal validity and reliability testing (for example KR-20 for the dichotomous items) was not undertaken. An informed consent form was attached to the questionnaire and given to the study participants. The informed consent was used to ensure that the study participants acknowledged understanding of the research study aims and objectives and understood that they could withdraw at any time. The identity of participants was protected as participants’ names were not required (anonymized).

The questionnaire was divided into four sections, with the first section consisting of twelve (12) single-response questions about the socio-demographic information of the participants such as age, sex, marital status, highest educational level, length of work in Medical Laboratory practice, rank in their Medical Laboratory settings and areas of specialty in medical laboratory science. The second section of the questionnaire consisted of twenty-one (21) single-response questions about general biosafety practices in the laboratory such as unsafe work practices, mouth-pipetting of laboratory specimens, knowledge of and use of personal protective equipment, disposal of sharps and contaminated materials, hepatitis B screening and vaccination, eye wash stations, hand hygiene, needle recapping, accident records and the minimum biosafety level for a testing laboratory. The third section of the questionnaire had nine (9) single-response questions on availability of, and knowledge about the use and maintenance of, laboratory equipment, including fire extinguishers (two items), biosafety cabinets, decontamination of work benches, centrifuge use and refrigerator temperature control. The fourth section of the questionnaire had five (5) single-response questions on workplace attitudes to and practices of biosafety in the laboratory.

#### Scoring and classification

Responses to questions were scored dichotomously (1 = correct or safe response; 0 = incorrect, do not know or unsafe response). Knowledge, attitude and practice scores were calculated as the percentage of the maximum score for each domain, and participants were classified as having good (80% or more), moderate (60-79%) or poor (below 60%) knowledge or practice. Questions on training history, availability of facilities and equipment (safety handbook, eye wash station, fire extinguisher, biosafety cabinet, restricted laboratory access), needle-prick exposure and socio-demographic characteristics were not scored and are reported descriptively. Fire safety was assessed with two items only (availability of a functional fire extinguisher and ability to use one).

The quantitative data were coded and double-entered into an Excel file. Data cleaning and validation was performed to achieve a clean set of data that was then exported to a Statistical Package for Social Sciences (SPSS) version 20 file for analysis. In the statistical analysis, frequencies, mean values and percentages were presented. Knowledge and practice scores were compared across respondent characteristics using Mann–Whitney (two groups) or Kruskal–Wallis (three or more groups) tests, and factors associated with knowledge and practice scores were examined in multivariable linear regression models. Factors associated with lifetime needle-prick injury were examined using Fisher’s exact or χ^2^ tests and a multivariable logistic regression model including sex, formal training, laboratory experience, accident records and needle recapping, with results reported as adjusted odds ratios and 95% confidence intervals. Needle-recapping behaviour was assessed using three response options: regularly, occasionally and not at all. For analysis, responses were categorized as (i) any recapping (regularly or occasionally) versus no recapping (not at all), and (ii) regular recapping versus occasional or no recapping.

## Ethical Clearance and Consent

Ethical approval for the study was obtained from the Bayelsa State Ministry of Health Ethical Committee with approval number 05072017, with individual written consent to participate in the study.

## Results

A total of 101 participants made up of 57 females (56.4%) and 44 males (43.6%) were involved in the study. The mean age (± standard deviation) of all participants was 33.8 ± 7.0 years. The qualifications of participants varied from Diploma (Medical Laboratory Assistant/Medical Laboratory Technician) to Master degree. Participants with Bachelor degree were 72% followed by 15% Master degree, 9% Associate of Medical Laboratory Science Council of Nigeria (AMLSCN) and 4% Diploma Certificate. 22 (21.8%), 46 (45.5%) and 33 (32.7%) of the participants had <1 year, 1–5 years and >5 years of work experience related to laboratory services, respectively. Participants from the Haematology laboratory were found to be 35%, followed by Chemical Pathology and Microbiology laboratory (29%) each, and 8% were from the Histopathology laboratory. Detailed basic characteristics of participants (Table 1).

**Table 1.** Basic characteristics of the studied population (n = 101)

| **Variable** | **n** | **%** |
|---|---|---|
| **Sex** |  |  |
| Male | 44 | 43.6% |
| Female | 57 | 56.4% |
| **Marital status** |  |  |
| Single | 42 | 41.6% |
| Married | 58 | 57.4% |
| Divorced | 0 | 0.0% |
| Widowed | 1 | 1.0% |
| **Highest Qualification** |  |  |
| Diploma (MLA/MLT) | 4 | 4.0% |
| AMLSCN | 9 | 8.9% |
| BSc/BMLS | 73 | 72.3% |
| MSc | 15 | 14.9% |
| PhD | 0 | 0.0% |
| **Laboratory Specialty** |  |  |
| Chemical Pathology | 29 | 28.7% |
| Haematology | 35 | 34.7% |
| Microbiology | 29 | 28.7% |
| Histopathology | 8 | 7.9% |
| **Years of Lab Experience** |  |  |
| <1Year | 22 | 21.8% |
| 1-5 Years | 46 | 45.5% |
| >5 Years | 33 | 32.7% |
| **Rank** |  |  |
| Senior MLS and Above | 63 | 62.4% |
| Junior Laboratorian | 38 | 37.6% |
| **Total** | **101** | **100.0%** |

### The level of awareness and practices of biosafety among Medical Laboratory personnel working in selected hospitals in Bayelsa State

The questionnaire administered on the participants asked questions on awareness of general biosafety in the laboratories where they practice. The study found that of the 101 participants, only about one-third, 36 (35.6%) had attended a formal biosafety training while majority 65 (64.4%) had not attended a biosafety training. Also, a high proportion 26 (72.2%) of the 36 participants who had ever attended a biosafety training have been retrained on biosafety in the last five (5) years. The minimum biosafety level for any testing laboratory was correctly identified by nearly half 49 (48.5%) of the total participants. Only 37 (36.6%) of the participants had a safety handbook in their laboratory. The knowledge of appropriate use and consistent usage of personal protective equipment was found to be a common practice in 86 (85.1%) of the participants. The awareness of the standard procedure for discarding media plates and biological samples was reported among one-third, 34 (33.7%), of participants. Similarly, the majority 88 (87.1%) were aware of the procedure for wearing/discarding personal protective equipment (PPE) while nearly all 93 (92.1%) were aware of the procedure for discarding used sharps in the laboratory. Fifty-nine (59) amounting to more than half 58.4% of the participants reported knowing the importance of and how to use eye wash station in the laboratory but only 25 (24.8%) had eye wash station in their laboratory. Availability of and consistent use of antibacterial hand wash to wash hands after laboratory activities was the most practiced among nearly all the participants 100 (99.0%) reporting that they have and use hand wash consistently. All the participants were aware of the importance of decontamination of workbench after laboratory analysis but one-fifth 20 (19.8%) carried out decontamination of their workbench after work. 98 (97.0%) of the participants reported knowing the risk of eating and drinking in the laboratory and 67 (66.3%) knew the reason for laboratory access restriction. A higher proportion, 66 (65.3%) of the participants demonstrated awareness of the availability and importance of hepatitis B vaccination as an occupational preventive measure. The reason for maintaining logbook for laboratory incident reporting is not known to 72 (71.3%) of the participants while the 29 (28.7%) of the participants that are aware of it do not have nor fill for incidents in their laboratory (Table 2).

**Table 2.** Awareness and practices of biosafety among Medical Laboratory personnel.

| **Variable** | **Yes, n (%)** | **No, n (%)** |
|---|---|---|
| Laboratory safety training | 36 (35.6%) | 65 (64.4%) |
| Retraining in the last 5 years (among the 36 who have attended a Laboratory Safety Training) | 26 (72.2%) | 10 (27.8%) |
| Minimum biosafety level testing laboratory | 49 (48.5%) | 52 (51.5%) |
| Safety handbook | 37 (36.6%) | 64 (63.4%) |
| Personal Protective Equipment (PPE) | 86 (85.1%) | 15 (14.9%) |
| Importance of decontamination of bench top | 101 (100.0%) | 0 (0.0%) |
| Daily decontamination of bench top | 20 (19.8%) | 81 (80.2%) |
| Risk of eating and drinking in the laboratory | 98 (97.0%) | 3 (3.0%) |
| Availability and consistent use of hand wash | 100 (99.0%) | 1 (1.0%) |
| Procedure for discarding media/biological samples | 34 (33.7%) | 67 (66.3%) |
| Availability of Vaccine for hepatitis B | 66 (65.3%) | 35 (34.7%) |
| Procedure for wearing/ discarding PPEs | 88 (87.1%) | 13 (12.9%) |
| Procedure for discarding used sharps | 93 (92.1%) | 8 (7.9%) |
| Eye wash station use in the laboratory | 59 (58.4%) | 42 (41.6%) |
| Availability of eye wash station in the laboratory | 25 (24.8%) | 76 (75.2%) |
| Reason for access restriction | 67 (66.3%) | 34 (33.7%) |
| Importance of Standard Operating Procedure (SOPs) | 99 (98.0%) | 2 (2.0%) |
| Reason for logbook for incident reporting | 29 (28.7%) | 72 (71.3%) |
| Availability of incident logbook (among the 29 aware of its purpose) | 0 (0.0%) | 29 (100.0%) |

*Note:* Values are presented as frequency (percentage). Percentages are calculated using 101 respondents as the denominator.

### The level of awareness and availability of biosafety equipment and their maintenance among Medical Laboratory personnel working in selected hospitals in Bayelsa State

Of the 101 participants in this study, about half 48 (47.5%) do not have a functional fire extinguisher in their laboratory but only 42 (41.6%) can operate a fire extinguisher. Only 14 (13.9%) of the participants had a functional biosafety cabinet in their laboratory, whereas 31 (30.7%) could use it effectively. However, more than half 61 (60.4%) of the study participants did not know how to maintain a biosafety cabinet and how to safely use centrifuge machine for the separation of specimens and other procedures. The highest areas of awareness among the Medical Laboratory personnel were in knowledge of the proper storage of chemicals and specimens at refrigerated temperature in the laboratory, where all participants reported having adequate knowledge (Table 3).

**Table 3.** Awareness and practices on biosafety equipment, emergency response, and workplace attitudes among Medical Laboratory personnel working in selected hospitals in Bayelsa State.

| **Variable** | **Yes, n (%)** | **No, n (%)** |
|---|---|---|
| **A. Biosafety equipment: availability, use and maintenance** |  |  |
| Availability of functional fire extinguisher | 53 (52.5%) | 48 (47.5%) |
| Use a fire extinguisher | 42 (41.6%) | 59 (58.4%) |
| Functional biosafety cabinet | 14 (13.9%) | 87 (86.1%) |
| Use of biosafety cabinet | 31 (30.7%) | 70 (69.3%) |
| Decontamination of Biosafety cabinet | 74 (73.3%) | 27 (26.7%) |
| Maintenance of biosafety cabinets | 40 (39.6%) | 61 (60.4%) |
| Safe use of centrifuge machine | 40 (39.6%) | 61 (60.4%) |
| Importance of maintaining temperature of storage refrigerator for chemicals | 101 (100.0%) | 0 (0.0%) |
| Importance of maintaining temperature of storage refrigerator for specimens | 101 (100.0%) | 0 (0.0%) |
| **B. Emergency response to occupational hazards** |  |  |
| Knowledge of occupational hazards | 72 (71.3%) | 29 (28.7%) |
| Purpose of maintaining records in the laboratory | 64 (63.4%) | 37 (36.6%) |
| Needle prick injury ever | 37 (36.6%) | 64 (63.4%) |
| Correct procedure when there is a needle prick | 62 (61.4%) | 39 (38.6%) |
| Cleaning of spills in the laboratory | 58 (57.4%) | 43 (42.6%) |
| **C. Workplace attitudes and practices** |  |  |
| Screened for vaccine-preventable diseases | 66 (65.3%) | 35 (34.7%) |
| Vaccinated against Hepatitis B | 47 (46.5%) | 54 (53.5%) |
| Mouth pipetting of chemicals/samples | 4 (4.0%) | 97 (96.0%) |
| Recaps used syringes/needles (regularly or occasionally) | 61 (60.4%) | 40 (39.6%) |

*Note:* Values are presented as frequency (percentage). Percentages are calculated using 101 respondents as the denominator.

### Awareness and expected emergency response to occupational hazard among laboratory personnel in Bayelsa State

This section of the questionnaire was centered on awareness of emergency response to laboratory occupational hazards. A greater proportion of participants, 72 (71.3%), have knowledge of occupational hazards associated with laboratory practice while more than half 64 (63.4%) reported knowing the purpose of maintaining records in the laboratory. Needle prick injury had happened to 37 (36.6%) of the laboratory personnel that participated in the study but 39 (38.6%) of the participants did not know the correct procedure of what to do when there is a needle prick injury. Furthermore, 43 (42.6%) did not know the procedure for cleaning up spills in the laboratory (Table 3).

### Workplace attitudes and practices of Medical Laboratory Personnel in Bayelsa State

On workplace attitudes and practices of medical Laboratory personnel, the study was centred on screening and vaccination for vaccine-preventable diseases and mouth pipetting of chemicals and specimens in the laboratory. Nearly two-thirds, 66 (65.3%) reported have been screened for vaccine-preventable diseases such as Hepatitis B required of health workers, especially Medical Laboratory Personnel, while only 47 (46.5%) had received hepatitis B vaccination, despite awareness of the availability and importance of hepatitis B vaccination for medical laboratory personnel. Majority of the study participants 97 (96.0%) reported that they no longer practice mouth pipetting for chemicals and biological samples while 4 (4.0%) are still involved in the practice of mouth pipetting in the laboratory. However, a good proportion of participants 61 (60.4%) still recap used syringes and needles in their laboratory practice as against 40 (39.6%) who have stopped recapping of syringes and needles during sample collection in their laboratory (Table 3).

### Factors associated with knowledge and practice

Knowledge differed by training, sex, experience, rank and time at the facility (Table 4). Trained staff scored 9.9 points higher (71.3 ± 13.2% vs 61.4 ± 13.9%, p<0.001); 25.0% of trained versus 9.2% of untrained staff had good knowledge. Trained staff were also far more likely to report knowing how to use a biosafety cabinet (58.3% vs 15.4%, p<0.001) and a fire extinguisher (63.9% vs 29.2%, p=0.001), and to keep accident records (44.4% vs 20.0%, p=0.012), but did not differ in handbook availability (p=0.83) or hepatitis B vaccination (55.6% vs 41.5%, p=0.21). Men scored higher than women (69.0% vs 61.8%, p=0.005) and those with >5 years’ experience scored higher than less experienced staff (71.1% vs about 62%, p=0.009). Staff in the “Senior MLS and above” category scored higher than junior staff (72.9% vs 62.4%, p=0.002); most senior staff had >5 years’ experience (19/24), so rank and experience overlap considerably in this sample. Specialty (p=0.14) and qualification (p=0.079) were not significantly associated with knowledge. Practice indices differed by training (71.3% vs 65.3%, p=0.044), with no other consistent pattern.

**Table 4.** Knowledge and practice indices by respondent characteristics (mean ± SD, %)

| **Characteristic** | **n** | **Knowledge** | **P** | **Practice** | **p** |
|---|---|---|---|---|---|
| **Formal training** |  |  | <0.001 |  | 0.044 |
| Trained | 36 | 71.3 ± 13.2 |  | 71.3 ± 18.5 |  |
| Untrained | 65 | 61.4 ± 13.9 |  | 65.3 ± 15.0 |  |
| **Sex** |  |  | 0.005 |  | 0.670 |
| Male | 44 | 69.0 ± 13.4 |  | 66.4 ± 16.8 |  |
| Female | 57 | 61.8 ± 14.5 |  | 68.2 ± 16.4 |  |
| **Laboratory experience** |  |  | 0.009 |  | 0.475 |
| <1 year | 22 | 62.9 ± 13.1 |  | 67.2 ± 14.7 |  |
| 1–5 years | 46 | 61.5 ± 14.6 |  | 69.2 ± 16.4 |  |
| >5 years | 33 | 71.1 ± 13.2 |  | 65.2 ± 17.9 |  |
| **Rank** |  |  | 0.002 |  | 0.136 |
| Senior MLS and above | 24 | 72.9 ± 13.1 |  | 63.4 ± 16.1 |  |
| Junior/other | 77 | 62.4 ± 13.9 |  | 68.7 ± 16.5 |  |
| **Qualification** |  |  | 0.079 |  | 0.313 |
| Below BSc | 13 | 57.3 ± 21.1 |  | 58.7 ± 24.1 |  |
| BSc/BMLS | 73 | 64.9 ± 12.5 |  | 69.1 ± 14.6 |  |
| MSc | 15 | 71.6 ± 14.0 |  | 67.0 ± 16.3 |  |
| **Specialty** |  |  | 0.142 |  | 0.894 |
| Chemical Pathology | 29 | 66.2 ± 16.4 |  | 64.5 ± 20.4 |  |
| Haematology | 35 | 63.0 ± 14.1 |  | 68.3 ± 16.2 |  |
| Microbiology | 29 | 67.2 ± 12.9 |  | 69.7 ± 15.4 |  |
| Histopathology | 8 | 54.8 ± 11.2 |  | 68.1 ± 7.1 |  |

*Note:* n applies to both knowledge and practice scores (101 respondents). Mann–Whitney (two groups) or Kruskal–Wallis (≥3 groups) p-values.

In the multivariable linear model (n=101; R^2^=0.20), formal training remained the only significant correlate of knowledge (+7.4 points, 95% CI 1.7–13.1, p=0.011); male sex (+4.4, −1.1 to 10.0), >5 years’ experience (+2.5, −4.4 to 9.5) and senior rank (+6.0, −1.3 to 13.4) were not significant after adjustment. The practice model explained little variance (R^2^=0.07); formal training was its only significant predictor (+7.8, 95% CI 0.8 to 14.9, p=0.029).

### Needle-prick injury

Lifetime needle-prick injury was reported by 37 of 101 respondents (36.6%; 95% CI 27.9–46.4). Prevalence was higher in men than women (45.5% vs 29.8%, p=0.145) (Table 5). It did not differ by training, experience, rank, qualification, specialty, hepatitis B vaccination, handbook availability or regular recapping (all p>0.2). In the multivariable model (n=101, 37 events), male sex showed a similar-sized but imprecise association (OR 2.48, 0.99–6.23, p=0.053).

**Table 5.** Factors associated with lifetime needle-prick injury.

| **Factor** | **Injured, n/N (%)** | **Crude p** | **Adjusted OR (95% CI)†** |
|---|---|---|---|
| Sex: male | 20/44 (45.5) | 0.145 | 2.48 (0.99–6.23) |
| Sex: female | 17/57 (29.8) |  | 1.00 |
| Formal training: yes | 13/36 (36.1) | 1.00 | 1.38 (0.52–3.63) |
| Formal training: no | 24/65 (36.9) |  | 1.00 |
| Experience: <1 year | 9/22 (40.9) | 0.648 | – |
| Experience: 1–5 years | 18/46 (39.1) |  | – |
| Experience: >5 years | 10/33 (30.3) |  | 0.44 (0.16–1.26) |
| Recaps needles regularly (vs occasionally or never): yes | 18/50 (36.0) | 1.00 | 0.79 (0.33–1.88) |
| Recaps needles regularly (vs occasionally or never): no | 19/51 (37.3) |  | 1.00 |
| Hepatitis B vaccinated: yes | 16/47 (34.0) | 0.681 | – |
| Hepatitis B vaccinated: no | 21/54 (38.9) |  | – |

*Note:* †Logistic regression including all five factors with adjusted ORs shown (n=101). Fisher’s exact or χ<sup>2</sup> test for crude p-values; Regular recapping refers to participants who reported recapping used syringes/needles regularly; the comparison group comprises those who reported occasional recapping or no recapping.

## Discussion

The study found that of the 101 participants, only 36 (35.6%) had ever attended formal biosafety training. The minimum biosafety level for any testing laboratory was correctly identified by 49 (48.5%) of the participants. Only 37 (36.6%) of the participants had a safety handbook in their laboratory. The knowledge of appropriate use and consistent use of personal protective equipment was found to be a common practice in 86 (85.1%) of the participants. A higher proportion, 66 (65.3%) of the participants had been screened for hepatitis B, and 14 (13.9%) of the participants had a functional biosafety cabinet for use in their laboratory, while only 31 (30.7%) knew how to use a biosafety cabinet. A majority, 61 (60.4%), of the participants did not know how to maintain a biosafety cabinet and/or how to safely use a centrifuge machine for separation of specimens and other procedures, respectively.

The report of this study revealed that 64.4% of the Medical Laboratory Personnel who participated in the study have not attended a formal biosafety training while awareness of specific practices varied widely, being high for sharps disposal (92.1%) but low for disposal of media and biological samples (33.7%) and for incident logbooks (28.7%). This is higher than the 32% without training in Al-Madinah, Saudi Arabia [21] and the 46.0% in Katsina, Nigeria [4], but lower than the 81.5% without training in Debre Berhan, Ethiopia [3]. Retraining was recorded in 72.2% of the 36 participants who had attended a biosafety training. The minimum biosafety level for any testing laboratory was correctly identified by only 48.5% of the total participants. This may reflect limited biosafety training for laboratory personnel, and possibly limited coverage of biosafety in training curricula, which warrants further study. Thirty-seven per cent (37%) of the participants in this study had a safety handbook/manual in their laboratory, which is higher than the 17.5% reported in Katsina [4] but lower than the 83.6% with a laboratory safety booklet in Al-Madinah [21]. The finding of 85.1% of participants with knowledge of appropriate use and consistent use of personal protective equipment is higher than the 60.5% who always wore protective coats or gowns and the 66.7% who wore gloves when handling infectious materials in Debre Berhan [3], although the measures differ. It was discovered that 24.8% had eye wash station in their laboratory which is much lower than the 85.0% reported in Al-Madinah [21].

Availability of and consistent use of antibacterial solutions to wash hands after laboratory activities was one of the most practiced practices among the participants, with nearly all 99.0% reported that they have and use handwashing hygiene protocols consistently. Good handwashing protocols and guidelines when maintained will no doubt remarkably help in breaking the chain of infection transmission. Hand hygiene among medical laboratory personnel in this study was slightly higher than the 92.6% who washed their hands before leaving the laboratory and the 96.3% who did so after handling biohazardous material in Debre Berhan [3]. Furthermore, all the participants were aware of the importance of decontaminating workbench areas after laboratory procedures or analysis but only 19.8% of them carry out decontamination of their workbench after work. The decontamination of workbench among the participants (19.8%) is much lower than the 83.9% who cleaned and decontaminated work surfaces at the end of each day in Debre Berhan [3]. The poor decontamination practices could be due to non-availability of decontaminants for use in the laboratory, which is a common occurrence in government owned hospitals, or the availability of laboratory cleaning staff whose responsibility it is to clean the laboratory after work. A further investigation is required to elucidate the reasons why Medical Laboratory Personnel do not decontaminate their workbenches after work.

The level of awareness and availability of biosafety equipment and their maintenance was poor among the studied participants. The poor practice of biosafety equipment maintenance reported in this study is consistent with our finding that only 14 (13.9%) participants had a functional biosafety cabinet (BSC) in their laboratory and only 30.7% knew how to use one. Functional biosafety cabinets were reported in 92.3% of laboratories in Al-Madinah [21], whereas only 18.5% of professionals in Debre Berhan had access to appropriate BSCs [3]. Knowledge of how to maintain a biosafety cabinet and how to safely use a centrifuge machine for separation of specimens and other procedures respectively was lacking among 60.4% of the participants. Decontamination of equipment before maintenance was reported by 61.7% of professionals in Debre Berhan [3], which is comparable in magnitude with the 73.3% found in this study for decontamination of biosafety cabinets. Although the use of fire extinguishers/fire stations is vital in the laboratory, just over half (52.5%) of the medical laboratory personnel have functional fire extinguishers in their laboratory compared with 96.1% reported in Al-Madinah [21]. The knowledge of occupational hazards associated with laboratory practice may be considered adequate by 71.3%. However, 38.6% of the participants did not know the correct procedure of what to do when there is a needle prick injury. Similarly, 63.4% of the study participants know the purpose of maintaining records in the laboratory and 28.7% know the purpose of the incidents logbook, but none of them maintains a laboratory incidents logbook, unlike the 61.7% with an incident/accident reporting system in Debre Berhan [3] and the 59.9% with an accident filing book in Al-Madinah [21].

Screening for vaccine-preventable diseases such as Hepatitis B and C is a basic requirement for health workers, especially Medical Laboratory personnel. The study shows that screening was done among 65.3% of the 101 participants. Despite the screening, only 46.5% of participants were vaccinated against hepatitis B, below the full coverage that WHO recommends for health-care workers [22], whereas 53.5% were not vaccinated at the time of the study. Given the needle-prick burden observed here, this represents an avoidable infection risk. This finding is comparable with the 50.9% hepatitis B vaccination reported among health workers in a south-eastern Nigerian tertiary hospital, where only 16.9% of those with sharps injuries took post-exposure prophylaxis [1], and is higher than the 30.9% vaccinated against hepatitis B among laboratory professionals in Debre Berhan, Ethiopia [3]. In our study 36.6% had ever experienced a needle-prick injury, compared with a 12-month prevalence of 27.5% (14/51) among laboratory scientists at a tertiary hospital in Nnewi, south-eastern Nigeria [1]; the two figures are not directly comparable because the recall periods differ [1].

In this study the most participants (96.0%) no longer practice mouth pipetting for chemicals and biological samples, like the 95.1% who used mechanical pipettes in place of mouth pipetting in Debre Berhan [3]. Surprisingly, 61 (60.4%) of our study participants reported that they still recap used syringes and needles in their laboratory practice while 40 (39.6%) have stopped recapping syringes and needles during sample collection. This percentage is slightly lower than the 67% who reported recapping needles after blood withdrawal in Al-Madinah [21]. The reason for this may be the non-availability of sharps containers in such laboratories. This would however require further investigation to understand the reasons why Medical Laboratory Personnel still recap needles after use in this era.

Most challenging is that 43 (42.6%) of the Medical Laboratory Personnel who participated in this survey did not know the procedure for the cleaning of laboratory spills. In contrast, more than 80% of laboratory workers in Al-Madinah, Saudi Arabia reported following guidelines for decontamination of sample spills [21]. It is very vital that all medical laboratory personnel be adequately informed and well knowledgeable in the handling of spills.

Compared with other Nigerian studies, the proportion of participants who had received formal biosafety training in this survey (35.6%) was lower than that reported at Katsina (54.0%) [4] and at the NCDC National Reference Laboratory (92.5% reported initial orientation) [11], while the availability of a safety manual (36.6%) was higher than in Katsina (17.5%). Regional data also suggest that training alone may not be sufficient: in Togo, trained professionals had better knowledge scores but not better attitude or practice scores, and the authors concluded that good practice also depends on organizational set-up and available resources [13]. This is consistent with our finding that knowledge of correct procedure (for example 92.1% for sharps disposal) coexisted with needle recapping (60.4%) and infrequent bench decontamination (19.8%), and it supports pairing training with supplies, supervision and audit.

The WHO Laboratory Biosafety Manual, 4th edition replaces risk groups and biosafety levels with risk-based control measures [2]. An item asking respondents to name the minimum biosafety level for a testing laboratory therefore reflects the earlier framework [20] on which the questionnaire was based, and future surveys should assess practical competence in laboratory risk assessment instead.

ISO 15189:2022 also points laboratories to ISO 35001:2019 for Biorisk management and aligns its safety requirements with ISO 15190:2020 [14–16].

Training was the only factor independently associated with knowledge and with practice scores after adjustment, in keeping with reports that trained laboratory staff had better knowledge in Nigeria [12] and Togo [13] and better biosafety compliance in Ethiopia [3], and the knowledge gains were concentrated in operational competencies—using a biosafety cabinet or fire extinguisher and keeping accident records—rather than in generic awareness. Training was not associated with hepatitis B vaccination or the presence of a handbook, suggesting that these depend on institutional provision, not individual education (in a south-eastern Nigerian tertiary hospital, display of relevant standard operating procedures and compliance with standard precautions were likewise associated with hepatitis B vaccination [1]), and that training must be accompanied by system-level action. The training effect on practice was less consistent across analyses (bivariate p=0.044), and the practice model explained little variance (R^2^=0.07), which is plausible: practice is shaped by supplies, workload and supervision as much as by knowledge. A study at the NCDC National Reference Laboratory similarly concluded that knowledge still needs to be translated into safe practice [12]. The weak correlation between knowledge and practice indices (ρ=0.19, p=0.062) supports this interpretation.

The lifetime prevalence of needle-prick injury in this study (36.6%) was lower than the pooled career-time prevalence of 56.2% reported for healthcare workers worldwide [23], the 50.0% (10 of 20) reported by laboratory workers at a Federal Medical Centre in southern Nigeria [24] and the 40.5% pooled prevalence of needlestick and sharp-object injuries among Ethiopian healthcare workers [25], although the occupational groups and reference periods differ. Injury prevalence was higher in men, although not significantly so after adjustment (adjusted OR 2.5, 95% CI 0.99–6.23); sex has been among the factors associated with needle-prick injury in a systematic review of studies from developing countries [26], although individual studies have shown inconsistent results [25]; this may reflect task allocation, specialty mix or reporting behaviour and warrants confirmation in larger samples. In contrast to the Ethiopian meta-analysis, in which lack of training and needle recapping were associated with injury [25], neither was associated with injury here (all p>0.2), which may reflect limited statistical power (37 events).

Senior staff scored higher on knowledge than junior staff in bivariate analysis, but the association was attenuated after adjustment (+6.0 points, 95% CI −1.3 to 13.4), probably because seniority and experience overlap (19 of 24 senior staff had >5 years’ experience); experience and training were likewise significant predictors of biosafety compliance among laboratory professionals in Debre Berhan [3]. Practice scores were lowest among those with 6–10 years at the facility, but this rests on a small cell (n=10), was not mirrored in knowledge scores and should be treated as a hypothesis.

## Conclusions, Recommendations and Limitations

This study found suboptimal knowledge and practice of biosafety and fire safety prevention practices among the laboratory workers surveyed in their day-to-day practice, thereby posing an additional risk to individuals, the environment and the community, including those who access Medical Laboratory services. Formal biosafety training was the only factor independently associated with higher knowledge and practice scores, whereas the absence of accident records was independently associated with lifetime needle-prick injury, although the cross-sectional design precludes causal inference. Hepatitis B vaccination and handbook availability did not differ by training, indicating that training should be accompanied by supplies, supervision and incident recording. The biosafety concept in medical laboratories is an important component of Good Clinical Laboratory Practice and requires basic minimum standards to avoid transmission of infection from person to person, the environment and the community.

## Recommendations

1. Safety manuals and standard operating procedures on laboratory specimen handling, laboratory waste disposal and the correct use of personal protective equipment should be provided for laboratories and Key Performance Indicators (KPIs) and thresholds should be defined to monitor compliance by relevant agencies and authorities.
2. Laboratories should perform and document a biosafety risk assessment in line with the WHO Laboratory Biosafety Manual, 4th edition, including certification and maintenance of biosafety cabinets and availability of sharps containers, eye wash stations and maintaining a functioning incident-reporting logbook [2,16]
3. Periodic training and retraining on biosafety and fire safety should be provided in all medical laboratories to improve awareness and practice among Medical Laboratory personnel, and should be backed by supervision, audit and provision of the necessary supplies and equipment [13].
4. A monitoring team should be set up by government and facilities to ensure compliance. Laboratory safety practices should not be compromised, for the safety of the Medical Laboratory personnel, patients, general healthcare workers, visitors and the community.

## Limitations of the Study

1. Data for this research study were self-reported by study participants. This limited the study because participants may not have truthfully answered the survey questions and may have been biased in their responses. Participants may have provided answers they believed the researcher wanted and expected.
2. Participants were a convenience sample of workshop attendees from 10 facilities, so the findings cannot be generalized to all medical laboratory personnel in Bayelsa State, and clustering by facility was not accounted for.
3. The cross-sectional design precludes causal inference about the factors associated with knowledge, practice or needle-prick injury, practice was not directly observed, and the data were collected in 2017 and may not reflect the current situation.
4. Fire safety was assessed with only two items, so conclusions on fire safety are limited
5. The sample size is modest, limiting power for subgroup and multivariable analyses

## Data Availability

data set available on request

https://docs.google.com/spreadsheets/d/1co8s0E9zxYwozqLO_kp2aZWTpCNup-Hn/edit?usp=sharing&ouid=103056103172187021448&rtpof=true&sd=true

